# Android-Based Explainable AI for Coexisting Anemia and Platelet Disorder Diagnosis Using CBC Data

**DOI:** 10.64898/2026.12.05.26369631

**Authors:** Shahadath Hossen, Ashadun Nobi, Md Kamal Uddin, Abdullah Al Mosabbir, Hanif Hossen, Moh Khalid Hasan, Joynal Abedin Imran, S M Sohel Rana, Israt Jahan, Md. Osman Ali

## Abstract

Complete blood count (CBC) is one of the most common and cost-effective diagnostic tests, providing critical insights into a person’s overall health. Accordingly, this study aims to develop a machine learning (ML)-based Android application for a three-task, multi-output classification framework for predicting anemia type, anemia severity, and platelet disorder from routine CBC data. A dataset of 4,000 samples was constructed using nine CBC parameters along with patient age and gender. Four ML models were trained and evaluated: K-Nearest Neighbors, Support Vector Machine, Logistic Regression, and Random Forest (RF). Specifically, rather than treating hematological diagnosis as a single multi-class problem, the proposed framework decomposed it into three clinically meaningful prediction tasks, enabling the detection of both individual and coexisting hematological abnormalities. Additionally, Shapley additive explanations were employed to interpret feature contributions and provide patient-level explanations. Among the evaluated models, the RF classifier demonstrated the best overall performance, achieving an exact-match test accuracy of 99.75%, a macro F1-score of 99.92%, and an AUC of 1.000. Furthermore, the framework successfully identified coexisting anemia subtypes, severity levels, and platelet disorders while distinguishing normal hematological profiles. Additionally, the deployed application achieved an inference time of 141 ms on a Samsung Galaxy S21. Overall, the proposed multi-task framework provides accurate, interpretable hematological diagnosis from routine CBC data and shows potential as a rapid, low-cost decision-support tool for rural and underserved healthcare settings.

**Author summary:** Hematological disorders are common worldwide and are often assessed using complete blood count (CBC) tests. However, interpreting CBC results can be challenging in low-resource settings where access to specialist support is limited. To address this gap, we compiled a dataset of 4,000 CBC samples collected from diagnostic centers in Noakhali, Bangladesh, and developed a machine learning framework for classifying anemia types, severity levels, and platelet disorders. We trained and compared four machine learning models, including K-Nearest Neighbors, Support Vector Machine, Logistic Regression, and Random Forest (RF). The RF model achieved the best performance, with 99.75% exact-match test accuracy, a macro F1-score of 99.92%, and an AUC of 1.000. We also used SHapley Additive exPlanations (SHAP) to identify important CBC features and explain individual model predictions. Finally, we integrated the trained RF model into an offline Android application, which achieved an inference time of 141 ms on a Samsung Galaxy S21. These findings highlight the potential of combining machine learning, explainable AI, and mobile technology to support fast and accessible hematological assessment, particularly in rural and underserved healthcare settings.

## 1 Introduction

Anemia is one of the most prevalent hematological disorders worldwide, affecting approximately 1.8 billion people. It represents a major global public health challenge, particularly among children, women of reproductive age, and older adults, owing to its widespread prevalence and significant impact on health outcomes. [1]. Complete blood count (CBC) is among the most frequently ordered laboratory tests due to its broad diagnostic relevance across a wide range of disorders [2]. As a fundamental and low-cost diagnostic tool, CBC provides critical insights into a patient’s hematologic and systemic health. Despite its widespread use, accurate interpretation of CBC results requires specialized expertise, which may be limited in many clinical settings, particularly in resource-constrained or high-volume environments. This highlights the growing need for intelligent, automated diagnostic systems that can assist healthcare providers by efficiently and reliably analyzing CBC data.

Recently, researchers have increasingly focused on developing machine learning (ML)-based systems to automate disease classification from CBC data. However, the existing literature reveals notable limitations in terms of disease scope, dataset size, and deployment feasibility. For instance, Sun et al. conducted binary malignancy-based classification to distinguish between cancerous and non-cancerous hematologic conditions, applying an artificial neural network (ANN) to a multi-center dataset comprising 1,751 samples with 26 CBC and morphology parameters, though age and gender were not included. The model achieved an Area Under the Curve (AUC) of 0.906, effectively identifying malignant hematologic diseases; however, it lacked subtype-level blood cancerous classification [3]. Likewise, Cheng et al. classified Hospital-Acquired Thrombocytopenia (HAT) and non-HAT cases in 10,369 postoperative Intensive Care Unit patients using a Gradient Boosting model with 28 clinical parameters and achieved an AUC of 0.834. Nevertheless, the study focused only on binary classification and did not explore broader hematological disorder differentiation [4]. Similarly, Pullakhandam et al. addressed iron status-based classification, differentiating iron deficiency anemia (IDA) from non-IDA cases using a Gradient Boosting (GB) model with Shapley additive explanations (SHAP) for interpretability. Trained on approximately 20,000 samples from the National Health and Nutrition Examination Survey and Kenyan populations with 22 features, including age and gender, the model achieved an AUC of 0.87 and a sensitivity of 0.98. Nevertheless, despite strong performance in nutritional anemia detection, their study was also confined to binary classification without extending to other anemia subtypes [5].

Likewise, Tepakhan et al. developed a GB model to classify anemia subtypes using red blood cells (RBC) indices and iron studies, distinguishing among IDA, thalassemia, and their co-occurrence with nine features, including age and gender on 1,143 samples. While GB achieved 90.7% accuracy with an AUC-ROC of 0.953 in the binary setting (IDA vs. thalassemia), its performance dropped to 80.4% accuracy with an AUC-ROC of 0.910 in the three-class problem (isolated IDA, isolated thalassemia, and co-occurrence), because the increased class complexity and overlapping hematological characteristics among coexisting conditions made discrimination more challenging [6]. Building on subtype-specific efforts, Vohra et al. used a hemoglobin (Hb) threshold–based classification with a Logistic Regression (LR) model to classify normocytic, microcytic, and macrocytic anemia into mild, moderate, and severe severity levels using 11 features, including age and gender, on 364 samples and achieved 94.44% accuracy. Nevertheless, the study did not consider normal cases or any platelet-related disorders [7].

In contrast, Gómez et al. adopted a mean corpuscular volume (MCV)-based anemia classification, categorizing anemia into microcytic, normocytic, and macrocytic types using MCV, and trained a Random Forest (RF) model on five features, including gender but excluding age, achieving 99.82% accuracy [8]. Although the study considered normal cases, it did not assess anemia severity.

In summary, most prior studies focus on anemia detection and subtype classification using ML models, often with limited disease scope and small or imbalanced datasets. An overview of these works, including dataset size, features, diseases classified, balancing techniques, models, and accuracy, is presented in Table 1. The closest comparable work [7] classified four conditions, namely normal, normocytic, microcytic, and macrocytic anemia with severity, using 11 features based on World Health Organization (WHO) anemia criteria and achieved 94.44% accuracy. However, this study did not consider any platelet-related disorders. From a clinical perspective, a patient may simultaneously suffer from multiple hematological disorders (e.g., anemia coexisting with platelet abnormalities), making single-disease classification medically unrealistic. Overall, most existing studies focus on non-coexisting hematological disorders, except for the study in [6], which is limited to only two coexisting diseases. In contrast, our study classifies six hematological condition groups, including normal, three anemia subtypes (normocytic, microcytic, and macrocytic with severity levels), and two platelet disorders (thrombocytopenia and thrombocytosis), using 11 features (nine CBC-derived parameters and two demographic), achieves 99.75% accuracy with a RF model, and delivers an Android-compatible diagnostic tool for reliable and accessible clinical assessment. Furthermore, SHAP-based explainability is incorporated to enhance model interpretability by identifying the most influential CBC features and providing clinically meaningful global and local explanations of the model decisions.

**Table 1.** Comparative Summary of Related Works on Hematological Disease Classification Using ML Models.

| **Ref.** | **Year** | **Dataset Size** | **No. Features** | **No. of Condition** | **Classification Basis** | **Proposed Model** | **Acc.** |
|---|---|---|---|---|---|---|---|
| [3] | 2025 | 1,751 | 26 | 2 | Malignancy | ANN | 85.70% |
| [4] | 2021 | 10,369 | 28 | 2 | Platelet count | GB | 0.834 (AUC) |
| [5] | 2024 | 20,000 | 22 | 2 | Iron status | GB | 97.00% |
| [6] | 2025 | 1,143 | 9 | 2 | RBC indices and iron studies | GB | 90.70% |
| [7] | 2022 | 364 | 11 | 3 | Hb threshold | LR | 94.44% |
| [8] | 2021 | 1,421 | 5 | 4 | MCV-based anemia | RF | **99.82%** |
| **Ours** | 2026 | 4,000 | 11 | **6** | Hb, MCV, and Platelets | RF | 99.75% |

**The main contributions of this paper are summarized as follows:**

1. Constructed a 4,000-sample CBC dataset using nine hematological and two demographic features.
2. Developed an RF-based, three-task classification framework with SHAP explainability to predict anemia type, anemia severity, and platelet disorder, covering six broad hematological condition groups and their coexisting combinations.
3. Deployment of the optimized RF model into an offline Android decision-support system, enabling fast, low-cost, and accessible hematological analysis for resource-limited healthcare settings.

## 2 Methods

The proposed system uses a multi-output classification framework to predict anemia type and platelet disorder using eleven features, including nine CBC-derived parameters, age, and gender. The framework covers six broad hematological condition groups: Normal, normocytic anemia, microcytic anemia, macrocytic anemia, thrombocytopenia, and thrombocytosis, with anemia severity classified as mild, moderate, or severe. The details of these features are presented in the subsection entitled *Dataset Preparation*. Rather than formulating hematological diagnosis as a single multi-class classification problem, the proposed approach adopts a multi-task learning framework in which the diagnostic process is decomposed into multiple clinically meaningful prediction tasks. This formulation allows coexisting hematological conditions to be represented naturally, reduces class sparsity arising from numerous phenotype combinations, and enables the generation of clinically valid diagnostic profiles beyond those explicitly observed during training. Four commonly used machine learning algorithms, namely K-Nearest Neighbors (KNN), Support Vector Machine (SVM), LR, and RF, are evaluated within this framework to identify the most suitable model for hematological diagnosis. A stratified train–test split is employed for model training and evaluation to ensure robust and reliable performance estimation. The best-performing model, RF, is subsequently integrated into an Android application to provide fully offline and accessible clinical decision support. To enhance model interpretability and clinical transparency, Explainable AI XAI techniques based on SHAP are incorporated to analyze feature contributions and provide both global and local explanations of the model predictions. The overall architecture of the proposed system is illustrated in Figure 1, and the workflow is described in the following subsections.

**Fig 1.**
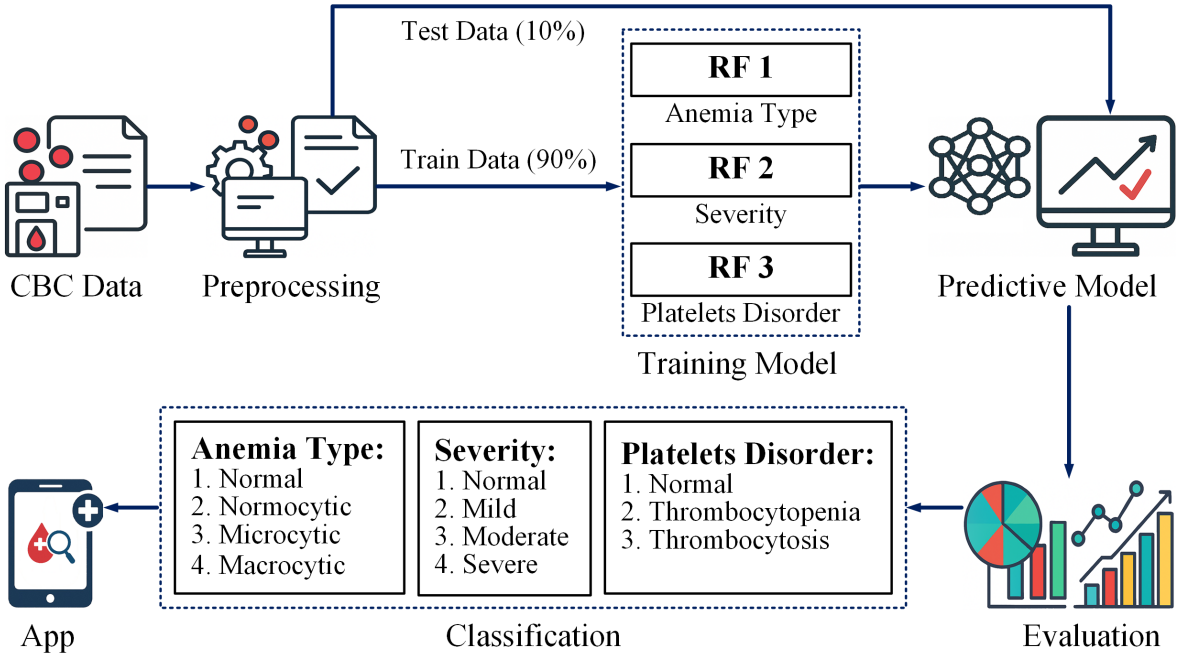
Block diagram of the proposed system.

### 2.1 Ethics Statement

Ethical approval for this study was obtained from the Ethics Committee of Noakhali Science and Technology University, under Reference No. NSTU/SCI/EC/2026/680. All CBC reports were fully anonymized before analysis, and no identifiable information was retained. As the dataset comprised de-identified routine diagnostic records, the requirement for informed consent was waived. Furthermore, clinical experts validated all diagnostic labels and parameters to ensure the reliability of the dataset.

### 2.2 Dataset Preparation

#### 2.2.1 Clinical Dataset Acquisition

The dataset used in this study, referred to as the CBCBD4000 Hematology Dataset, consists of 4,000 anonymized CBC reports collected from diagnostic hospitals in Noakhali 3814, Bangladesh, between 9 November 2024 and 7 April 2026. Following ethics committee approval on 28 October 2026, the authors received access to the final de-identified dataset on 1 November 2026. These reports were primarily generated using the Mindray BC-5000 Auto Hematology Analyzer (Mindray, China) and Maccura F580 Automatic Hematology Analyzer (Maccura, China), widely adopted clinical instruments for routine blood testing. A set of nine CBC parameters was selected for model training based on expert clinical guidance: RBC, Hb, hematocrit (HCT), MCV, mean corpuscular hemoglobin (MCH), mean corpuscular hemoglobin concentration (MCHC), red cell distribution width (RDW), white blood cells (WBC), and Platelets. These features were chosen for their clinical relevance to detect the six targeted hematological conditions. Patient age and gender were also included to account for physiological variability, ensuring that the feature set was both interpretable and clinically meaningful.

Following this selection, the dataset consists of 4,000 CBC records aged 15 to 100 years, including 2,920 females (73.0%) and 1,080 males (27.0%), reflecting real-world hematology testing patterns where CBC screening is more frequently performed among women. The age distribution spans multiple age groups, with 955 patients between 15–24 years, 736 between 25–34, 589 between 35–44, 565 between 45–54, 525 between 55–64, 431 between 65–74, 154 between 75–84, and 33 between 85–100 years. It is important to note that individuals younger than 15 years were not included in this study because CBC reference values change dynamically throughout growth and development in pediatric populations, leading to age-specific hematological profiles that differ substantially from adult norms and require separate pediatric reference intervals for accurate interpretation [9]. Furthermore, pregnancy status was not considered due to its sensitive clinical nature; therefore, all female subjects were treated as non-pregnant when applying Hb-based anemia thresholds. This may introduce labeling bias, particularly within the Hb range of 11.0–11.9 g/dL, and minor discrepancies in anemia severity grading, reflecting real-world constraints in routine CBC-based screening systems.

The Pearson correlation matrix shown in Figure 2 illustrates the relationships among the selected CBC features. Notably, strong positive correlations were observed between Hb–HCT (*r* = 0.93) and MCV–MCH (*r* = 0.93), whereas RDW exhibited moderate negative correlations with several erythrocyte indices. Overall, most feature pairs showed weak-to-moderate correlations, thereby indicating limited multicollinearity and providing complementary rather than redundant information for hematological classification.

**Fig 2.**
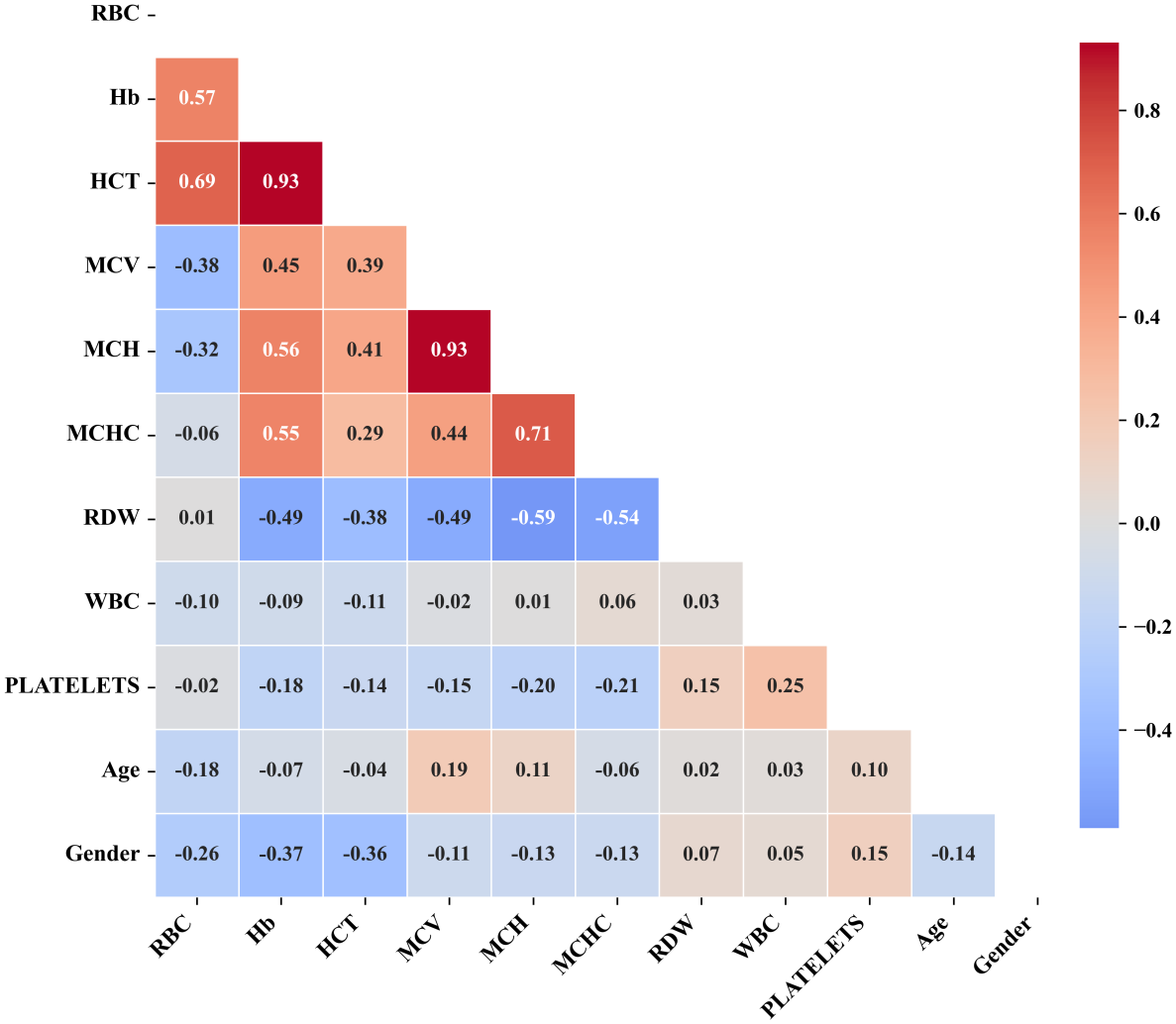
CBC Correlation Heatmap.

With respect to cohort characteristics, the baseline profile reveals distinct hematological differences between coexisting and non-coexisting groups, as shown in Table 2. The coexisting group showed significantly lower Hb, RBC, and HCT levels, along with higher RDW and reduced MCHC (all p *<* 0.001), indicating pronounced erythrocyte abnormalities. In contrast, MCV and MCH did not differ significantly between groups, while WBC counts remained comparable (p = 0.208). Additionally, platelet levels were significantly higher in the coexisting group (p = 0.038), and the proportion of males was lower compared to the non-coexisting group (p *<* 0.001). Collectively, these findings suggest that the coexisting class reflects a compounded hematological disorder driven by concurrent alterations in erythrocyte indices and platelet dynamics, supporting its distinction as a clinically relevant phenotype.

**Table 2.** Cohort characteristics of coexisting and non-coexisting groups.

| **Variables** | **Non-coexisting (n=3245)** | **Coexisting (n=755)** | **p-value** |
|---|---|---|---|
| Age (years) | 41.54 ± 18.32 | 39.17 ± 17.93 | 0.001 |
| Male, n (%) | 935 (28.8) | 144 (19.1) | < 0.001 |
| RBC (×10<sup>12</sup>/L) | 4.37 ± 0.60 | 4.10 ± 0.58 | < 0.001 |
| Hb (g/dL) | 11.26 ± 1.79 | 10.46 ± 1.34 | < 0.001 |
| HCT (%) | 36.24 ± 5.03 | 34.15 ± 4.38 | < 0.001 |
| MCV (fL) | 83.40 ± 8.82 | 83.92 ± 8.83 | 0.147 |
| MCH (pg) | 25.97 ± 3.52 | 25.81 ± 3.26 | 0.219 |
| MCHC (g/dL) | 30.62 ± 1.66 | 30.27 ± 1.46 | < 0.001 |
| RDW (%) | 14.93 ± 2.59 | 15.48 ± 2.60 | < 0.001 |
| WBC (×10<sup>9</sup>/L) | 9.47 (7.65–11.59) | 9.64 (7.65–11.90) | 0.208 |
| Platelets (×10<sup>9</sup>/L) | 288 (230–348) | 454 (125–502) | 0.038 |

**Table 3.** Hematological classification criteria and diagnostic thresholds used for disease labeling.

| **Diagnostic Criteria** |  |  | **Conditions** | **Ref.** |
|---|---|---|---|---|
| Normal (No Disease) |  |  | RBC: Male 4.5–5.5 ×10<sup>6</sup>/µL, Female 3.8–4.8 ×10<sup>6</sup>/µL;<br>Hb: Male 13–17 g/dL, Female 12–15 g/dL;<br>HCT: Male 40–50%, Female 36–46%;<br>MCV: 83–101 fL; MCH: 27–32 pg;<br>MCHC: 31.5–34.5 g/dL; RDW: 11.6–14.0%;<br>WBC: 4,000–10,000 /µL; Platelets: 150,000–450,000 /µL | [10, 11] |
| Anemia | Morphological | Normocytic | Hb Male < 13 g/dL, Female < 12 g/dL; MCV 80–100 fL | [12] |
|  |  | Microcytic | Hb Male < 13 g/dL, Female < 12 g/dL; MCV < 80 fL |  |
|  |  | Macrocytic | Hb Male < 13 g/dL, Female < 12 g/dL; MCV > 100 fL |  |
|  | Severity | Mild | Hb 11.0–12.9 g/dL (Male), 11.0–11.9 g/dL (Female) | [15] |
|  |  | Moderate | Hb 8.0–10.9 g/dL |  |
|  |  | Severe | Hb < 8.0 g/dL |  |
| Thrombocytopenia |  |  | Platelets < 150,000 /µL | [13] |
| Thrombocytosis |  |  | Platelets > 450,000 /µL | [14] |

#### 2.2.2 Data Preparation Pipeline

Based on this dataset, diagnostic classes were assigned using expert-informed rule-based logic covering six hematological conditions, including anemia subtypes with severity and platelet disorders. The clinical thresholds used to define these conditions are presented in Table 5, while the complete rule-based labeling procedure is summarized in Algorithm 1. These thresholds were established based on standard clinical ranges reported in authoritative medical textbooks [10–14] and WHO guidelines [15], and were subsequently reviewed by a practicing and experienced hematologist and an MBBS physician who are co-authors of this study.

##### Algorithm 1 CBC-Based Hematological Classification Algorithm.

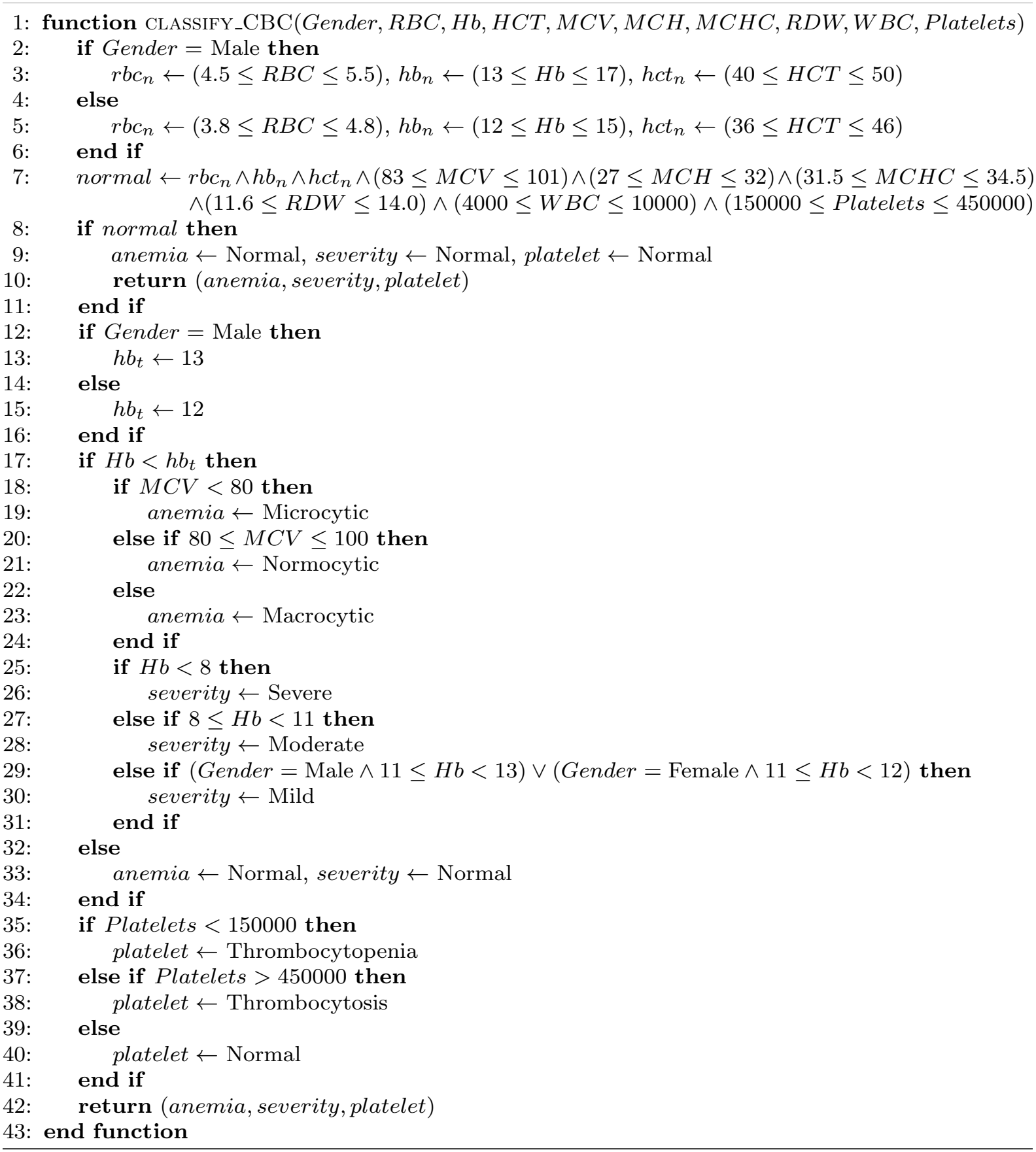

It is important to note that diagnostic labels were generated using rule-based thresholds from Hb, MCV, and Platelets, whereas the models were trained on the full CBC profile. Additional features such as RBC, RDW, MCH, MCHC, HCT, WBC, and age provided complementary clinical information, enabling the models to capture biomarker interactions, reduce borderline misclassification, and better reflect biological variability beyond deterministic thresholding. Unlike purely rule-based systems that rely on fixed cutoffs, machine learning can model complex feature interactions, support probabilistic prediction, and improve generalization across diverse clinical conditions. Moreover, the framework minimizes data leakage by using only raw laboratory measurements rather than explicit rule outputs, ensuring a clinically consistent and non-circular learning process.

#### 2.2.3 Clinical Dataset Statistics

The distribution of diagnostic classes in the proposed dataset is categorized into non-coexisting and coexisting hematological conditions, as summarized in Table 4. Overall, the dataset contains 3,245 non-coexisting cases (81.12%) and 755 coexisting cases (18.88%). Among the non-coexisting cases, the Normal class accounts for 639 samples. The anemia group forms a substantial portion of the dataset, with 1,266 normocytic, 1,064 microcytic, and 34 macrocytic anemia cases distributed across mild, moderate, and severe severity levels, resulting in 1,679 moderate, 1,278 mild, and 162 severe anemia cases. In addition, platelet-only disorders include 160 thrombocytopenia and 82 thrombocytosis cases. Furthermore, the dataset captures real clinical scenarios through coexisting conditions, where platelet disorders occur with different anemia types and severities. In particular, 365 cases correspond to thrombocytopenia coexisting with anemia, while 390 cases represent thrombocytosis coexisting with anemia. Overall, this distribution demonstrates the presence of both single-disease and multi-disease cases, enabling realistic multi-condition hematological diagnosis.

**Table 4.** Diagnosis class distribution.

| **Category** | **Diseases** |  |  | **Count** | **Total Count** |
|---|---|---|---|---|---|
| Non-coexisting | Normal |  |  | 639 | 639 |
|  | Anemia | Normocytic | Moderate | 649 | 1266 |
|  |  |  | Mild | 586 |  |
|  |  |  | Severe | 31 |  |
|  |  | Microcytic | Moderate | 611 | 1064 |
|  |  |  | Mild | 363 |  |
|  |  |  | Severe | 90 |  |
|  |  | Macrocytic | Moderate | 21 | 34 |
|  |  |  | Mild | 13 |  |
|  |  |  | Severe | - |  |
|  | Platelets Diseases | Thrombocytopenia |  | 160 | 242 |
|  |  | Thrombocytosis |  | 82 |  |
| Coexisting | Thrombocytopenia | Mild Normocytic Anemia |  | 146 | 365 |
|  |  | Moderate Normocytic Anemia |  | 129 |  |
|  |  | Moderate Microcytic Anemia |  | 55 |  |
|  |  | Mild Microcytic Anemia |  | 18 |  |
|  |  | Moderate Macrocytic Anemia |  | 10 |  |
|  |  | Severe Microcytic Anemia |  | 5 |  |
|  |  | Mild Macrocytic Anemia |  | 2 |  |
|  | Thrombocytosis | Mild Normocytic Anemia |  | 125 | 390 |
|  |  | Moderate Normocytic Anemia |  | 122 |  |
|  |  | Moderate Microcytic Anemia |  | 80 |  |
|  |  | Severe Microcytic Anemia |  | 27 |  |
|  |  | Mild Microcytic Anemia |  | 25 |  |
|  |  | Severe Normocytic Anemia |  | 9 |  |
|  |  | Moderate Macrocytic Anemia |  | 2 |  |

**Table 5.** Hematological classification criteria and diagnostic thresholds used for disease labeling.

#### 2.2.4 Multi-Task Learning Framework

To address class imbalance, the proposed system reformulates hematological diagnosis as a multi-task learning framework instead of a single multi-class classification problem. The model independently predicts anemia type, anemia severity, and platelet disorder, a clinically grounded decomposition that reduces class sparsity and mitigates the impact of rare classes (e.g., Macrocytic anemia, n = 34) through shared representations across related hematological patterns. This parameter sharing improves learning stability and generalization for underrepresented classes. Additionally, the framework enables clinically valid phenotype combinations beyond those seen in training data, producing a more interpretable and deployable diagnostic system. Consequently, the model captures meaningful relationships between CBC parameters and hematological abnormalities, allowing generalization to unseen but clinically valid combinations (e.g., Macrocytic Severe Anemia), thereby improving robustness, interpretability, and clinical applicability.

A hybrid encoding strategy was used to preserve clinical semantics in multi-output classification. Anemia type and platelet disorder were one-hot encoded to avoid artificial ordinal relationships, while severity was encoded ordinally (Normal = 0, Mild = 1, Moderate = 2, Severe = 3) to retain clinical progression. This approach supports robust learning across models while maintaining interpretability and consistency with medical definitions.

### 2.3 Machine Learning Algorithms

Four commonly used machine learning algorithms, namely KNN, SVM, LR, and RF, were evaluated within a multi-task classification framework. Rather than formulating hematological diagnosis as a single multi-class problem, the task was decomposed into three clinically meaningful prediction tasks, each learned by an independent classifier using the same CBC feature set. This formulation supports coexisting hematological conditions, reduces class sparsity, and enables clinically valid phenotype combinations. Specifically, KNN classifies samples based on the majority label of their nearest neighbors in the feature space, SVM constructs optimal decision boundaries by maximizing class margins, LR estimates class probabilities through a logistic function and provides an interpretable baseline, and RF employs an ensemble of decision trees to improve predictive performance, robustness, and generalization. These algorithms were comparatively evaluated, with RF ultimately selected as the final model due to its superior performance across all diagnostic tasks.

#### 2.3.1 K-Nearest Neighbors

Among non-parametric learning algorithms, the KNN method is an instance-based learning algorithm well-suited for structured medical data [16]. Its simplicity and effectiveness in recognizing health-related patterns make it a strong candidate for clinical machine learning tasks. Given a new unlabeled sample, KNN computes its distance from all training samples, typically using the Euclidean distance:

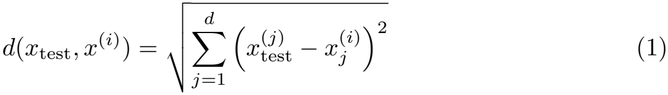

The algorithm then identifies the *K* nearest neighbors and assigns the new sample to the most frequent class among them using majority voting:

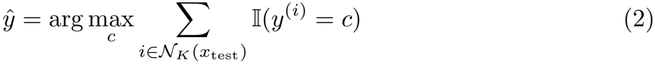

where *N_K_*(*x*_test_) is the set of *K* closest training instances and I(*·*) is the indicator function.

An application of KNN is shown in Figure 3(a). For *K* = 3, the majority class among the 3 nearest points is Class A, while for *K* = 11, it is Class B, showing how *K* affects the classification boundary.

**Fig 3.**
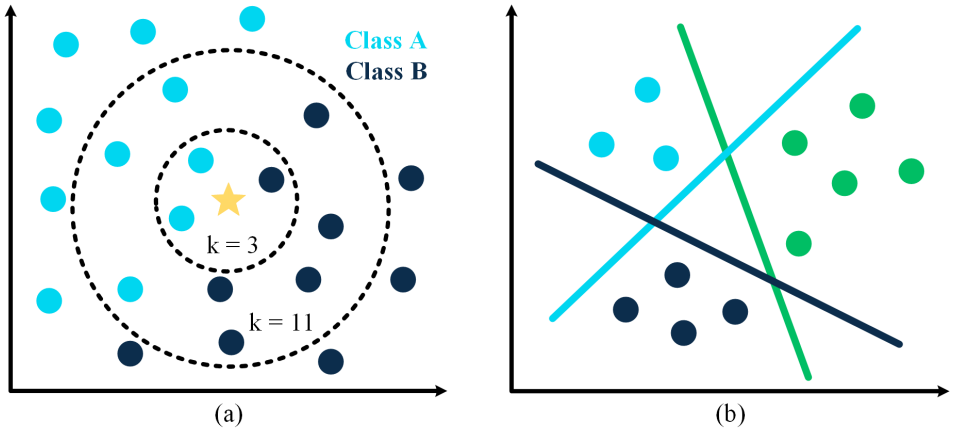
Illustrations of the ML models: (a) KNN, (b) LR.

KNN performs best on normalized, low- to moderate-dimensional data where similar samples cluster in feature space. In healthcare, it is particularly useful for classifying conditions such as anemia based on parameters like Hb, WBC, and platelet count. Since KNN requires no training, it enables real-time, interpretable classification, which is advantageous in clinical settings demanding transparency and quick decisions.

#### 2.3.2 Logistic Regression

LR is a popular supervised learning algorithm that can be extended to multiclass classification problems [17] using the One-vs-Rest (OvR) strategy. OvR decomposes a multiclass problem with *K* classes into *K* independent binary classification problems. For each class *k*, a binary LR classifier is trained to distinguish class *k* (positive) from all other classes (negative). The probability that an input **x** belongs to class *k* is modeled using the logistic function:

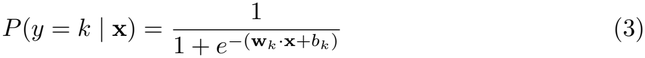

where **w***_k_* and *b_k_* represent the weight vector and bias term for the classifier corresponding to class *k*. During inference, the class with the highest predicted probability is selected:

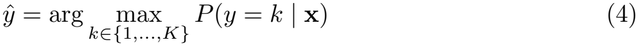

Each OvR classifier is a simple logistic model, which makes the system interpretable and suitable for clinical settings. OvR scales efficiently by training independent binary models for each class. Logistic Regression provides well-calibrated probabilities that support uncertainty estimation and works best on structured, linearly separable or approximately linear biomedical data. An illustration of LR is shown in Figure 3(b).

In healthcare, where data are often limited and heterogeneous, LR with OvR is well-suited because of its transparency and reliability. It has been effective in tasks such as classifying anemia subtypes from CBC parameters by providing probabilistic predictions that improve clinical decision support and aid diagnosis and patient management.

#### 2.3.3 Support Vector Machine

SVMs are widely used for classification and regression due to their strong theoretical foundation, robustness, and high generalization ability [18]. SVM identifies an optimal hyperplane that separates data points of different classes with the maximum margin, defined as:

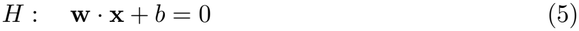

where **w** is the normal vector, *b* is the bias term, and **x** is the feature vector. For correct classification, SVM aims to satisfy:

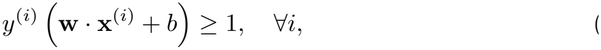

while minimizing ∥**w**∥^2^ to maximize the margin. An illustration is shown in Figure 4(a).

**Fig 4.**
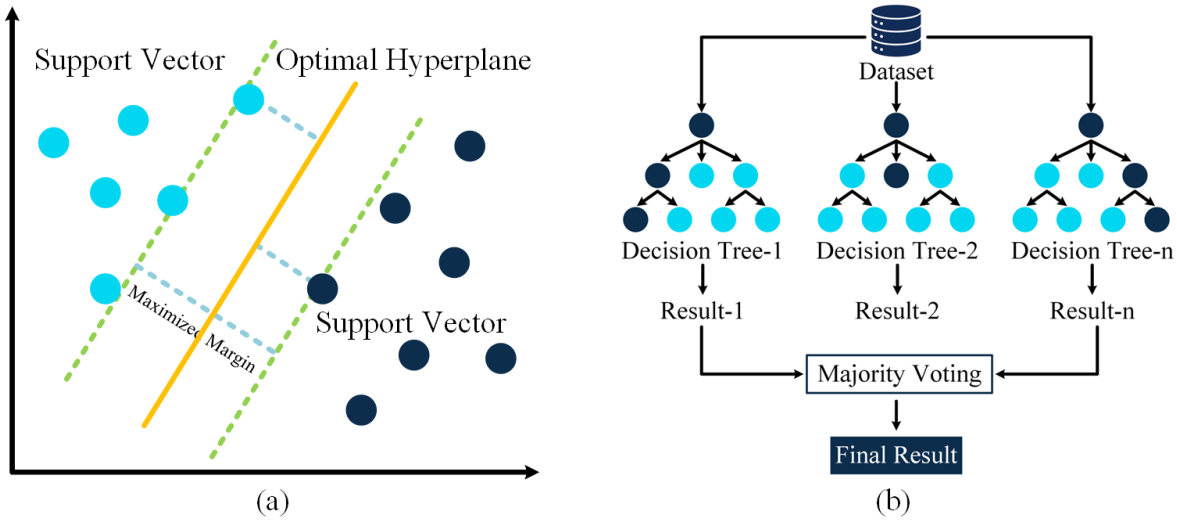
Illustrations of the ML models: (a) SVM, (b) RF.

For non-linear and non-separable data, SVM employs the *kernel trick* to transform data into a higher-dimensional space, where linear separation becomes feasible. The soft-margin SVM optimization problem is:

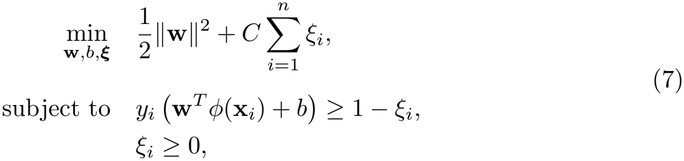

where *ϕ*(*·*) is a nonlinear mapping, *ξ_i_* are slack variables, and *C* balances margin width and classification error. The *Radial Basis Function* kernel is commonly used:

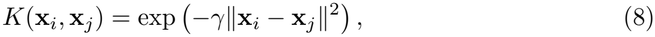

with *γ* controlling the kernel width; in this study, gamma=’scale’ was used. For multiclass problems, the *one-vs-one* strategy trains 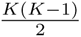 binary classifiers and aggregates results via majority voting.

SVM’s capability to handle high-dimensional, imbalanced, and feature-rich datasets makes it particularly effective in biomedical applications. In healthcare, it has been applied to disease classification, biomarker identification, and clinical decision support, including anemia subtype classification from CBC parameters, where interpretability and precision are crucial.

#### 2.3.4 Random Forest Algorithm

RF is a supervised ensemble learning algorithm widely recognized for its effectiveness in classification tasks [19]. It constructs a collection of decision trees using bootstrap sampling and random feature selection to improve prediction accuracy and control overfitting. Each tree is trained on a randomly resampled subset of the data, and at each node, a random subset of features is considered for splitting. Final predictions are made through majority voting across all trees in the ensemble. An illustration of RF is shown in Figure 4(b).

The quality of a split is typically evaluated using the Gini Index, an impurity measure defined as

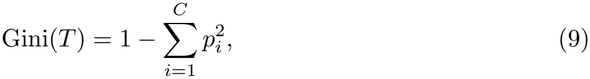

where *p_i_* is the proportion of class *i* in node *T*, and *C* is the total number of classes. This randomness in both data and feature selection reduces correlation among trees, which improves generalization and enhances robustness.

Theoretical analyses show that the generalization error of RF converges as the number of trees increases and is bounded by the strength *s* of individual classifiers and their average correlation *ρ̄*, as follows:

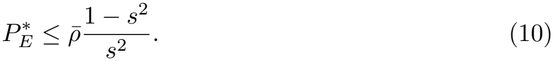

This bound indicates that optimal performance is achieved when individual trees are both accurate (high strength) and diverse (low correlation).

In this study, RF is used for disease classification with CBC data, effectively capturing nonlinear relationships and resisting noise and outliers. Its ensemble approach reduces overfitting, particularly in settings with imbalanced classes and synthetic data augmentation. Additionally, RF provides feature importance metrics that improve interpretability, a vital aspect of clinical decision support systems. These characteristics make RF a reliable and robust choice for healthcare classification tasks.

### 2.4 Explainability with XAI

To enhance the transparency and interpretability of the proposed framework, SHAP was employed as the XAI technique. Specifically, SHAP quantifies the contribution of each CBC feature to the model predictions across the three diagnostic tasks, providing both global and local explanations. Accordingly, feature importance analysis was used to identify the most influential hematological parameters, while SHAP waterfall plots were generated to interpret individual patient-level predictions. This improves the clinical reliability and interpretability of the proposed multi-task diagnostic system.

### 2.5 Evaluation Matrix

To comprehensively evaluate model performance, we employed standard classification metrics: accuracy, precision, recall, F1-score, and 95% confidence interval (CI). These metrics are essential for analyzing the diagnostic capabilities of the models, especially in the context of potential class imbalance. Each metric provides a different perspective on the classifier’s effectiveness:

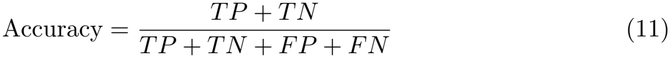

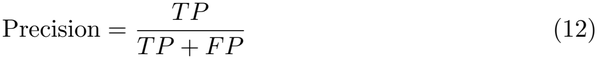

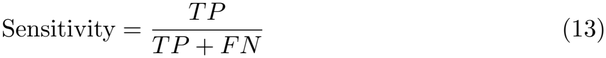

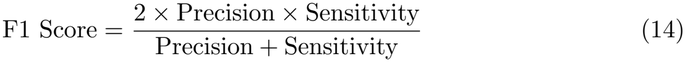

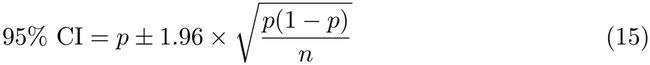

where *p* denotes the observed accuracy and *n* represents the total number of test samples. To ensure robust and unbiased evaluation, a stratified 10-fold cross-validation strategy was adopted. Each fold contained approximately 10% of samples from every diagnostic category, maintaining the original class distribution across splits. This stratification helps prevent performance inflation due to class imbalance and allows fairer comparison between models. All performance metrics were computed per fold and averaged across the 10 folds to obtain stable and generalizable estimates of each model’s diagnostic reliability.

### 2.6 Experimental Setup

All experiments were conducted using Python 3.11.11 and scikit-learn 1.2.2. Hyperparameters were optimized using GridSearchCV. Because diagnosis was formulated as a multi-task problem, data partitioning was performed using the joint phenotype defined by anemia type, severity, and platelet disorder labels. Rare phenotype combinations with fewer than 10 samples were retained in the training set, while the remaining phenotype distribution was preserved through stratified splitting into 90% training and 10% testing subsets. Four ML algorithms, namely KNN, LR, SVM, and RF, were evaluated. RF achieved the best performance and was selected as the final model. The optimized RF model used 100 trees, a maximum depth of 6, a minimum split threshold of 27 samples, and a minimum leaf size of 5 samples, thereby reducing overfitting and improving generalization.

### 2.7 Android Application Deployment

To enable real-world clinical applicability, an offline-capable Android application was developed for on-device multi-task classification of hematological conditions using nine CBC parameters along with age and gender. The trained Random Forest model was exported to ONNX format and deployed using ONNX Runtime Mobile within a Java-based Android application. To ensure consistency between training and inference, the same preprocessing pipeline was replicated on-device, including z-score normalization and categorical label encoding. The application provides a lightweight user interface for entering CBC parameters and returns predicted diagnostic outputs along with class-wise probabilities, without requiring internet connectivity. Performance evaluation across multiple Android devices demonstrated efficient inference time (less than 300 ms) and stable operation, highlighting its suitability for deployment in resource-constrained and point-of-care settings.

## 3 Results

### 3.1 Model Performance

To assess the diagnostic performance of various ML algorithms on CBC data, we conducted an exact-match-based comparative analysis of four classifiers, namely KNN, LR, SVM, and RF, across the three diagnostic tasks. The results are summarized in Table 6. Among the evaluated models, RF achieved the highest exact match (overall) performance, with a test accuracy of 99.75%, a macro F1-score of 99.92%, and a cross-validation accuracy of 99.68%. Furthermore, RF exhibited a narrow 95% CI of 99.25–100.00, indicating excellent predictive capability and stability. LR ranked second, achieving a test accuracy of 98.50% and an F1-score of 97.72%, demonstrating strong generalization performance. SVM achieved moderate performance with a test accuracy of 93.00% and an F1-score of 95.73%. In contrast, KNN produced the lowest test accuracy of 84.00%, despite achieving a perfect training accuracy of 100.00%, suggesting substantial overfitting.

**Table 6.** Performance comparison of different ML algorithms.

| **Model** | **Accuracy** |  |  | **Recall** | **Precision** | **F1-Score** | **95% CI** |
|  | **Train** | **Test** | **CV** |  |  |  |  |
|---|---|---|---|---|---|---|---|
| KNN | **100.00** | 84.00 | 82.38 | 82.41 | 95.43 | 86.34 | 80.25–87.25 |
| SVM | 99.56 | 93.00 | 93.20 | 94.98 | 96.81 | 95.73 | 90.25–95.50 |
| LR | 99.50 | 98.50 | 98.45 | 98.50 | 96.84 | 97.72 | 97.25–99.50 |
| RF | 99.83 | **99.75** | **99.68** | **99.75** | **99.94** | **99.92** | **99.25–100.00** |

To further investigate the diagnostic behavior of the best-performing model, a class-wise evaluation of the RF classifier was conducted across the three hematological diagnostic tasks, as summarized in Table 7. For anemia type classification, RF achieved an overall accuracy and macro F1-score of 99.75% and 99.76% respectively. Perfect performance was obtained for the Macrocytic and Normocytic classes, while the Microcytic class achieved an F1-score of 99.61% due to a small number of misclassifications. The Normal class yielded the lowest recall of 98.86%, although precision remained at 100.00%, indicating that a small number of normal cases were classified as anemia. For anemia severity prediction, RF achieved perfect performance across all classes, including Mild, Moderate, Severe, and Normal, with 100.00% accuracy, precision, recall, and F1-score. Similarly, platelet disorder classification achieved perfect results for Thrombocytopenia, Thrombocytosis, and Normal classes, with all evaluation metrics reaching 100.00%. Notably, the model maintained perfect classification performance even for minority classes such as Macrocytic anemia and Severe anemia, despite their relatively low support. Overall, these results demonstrate that the RF model effectively captures discriminative hematological patterns across all diagnostic tasks, providing highly reliable and clinically interpretable predictions.

**Table 7.**
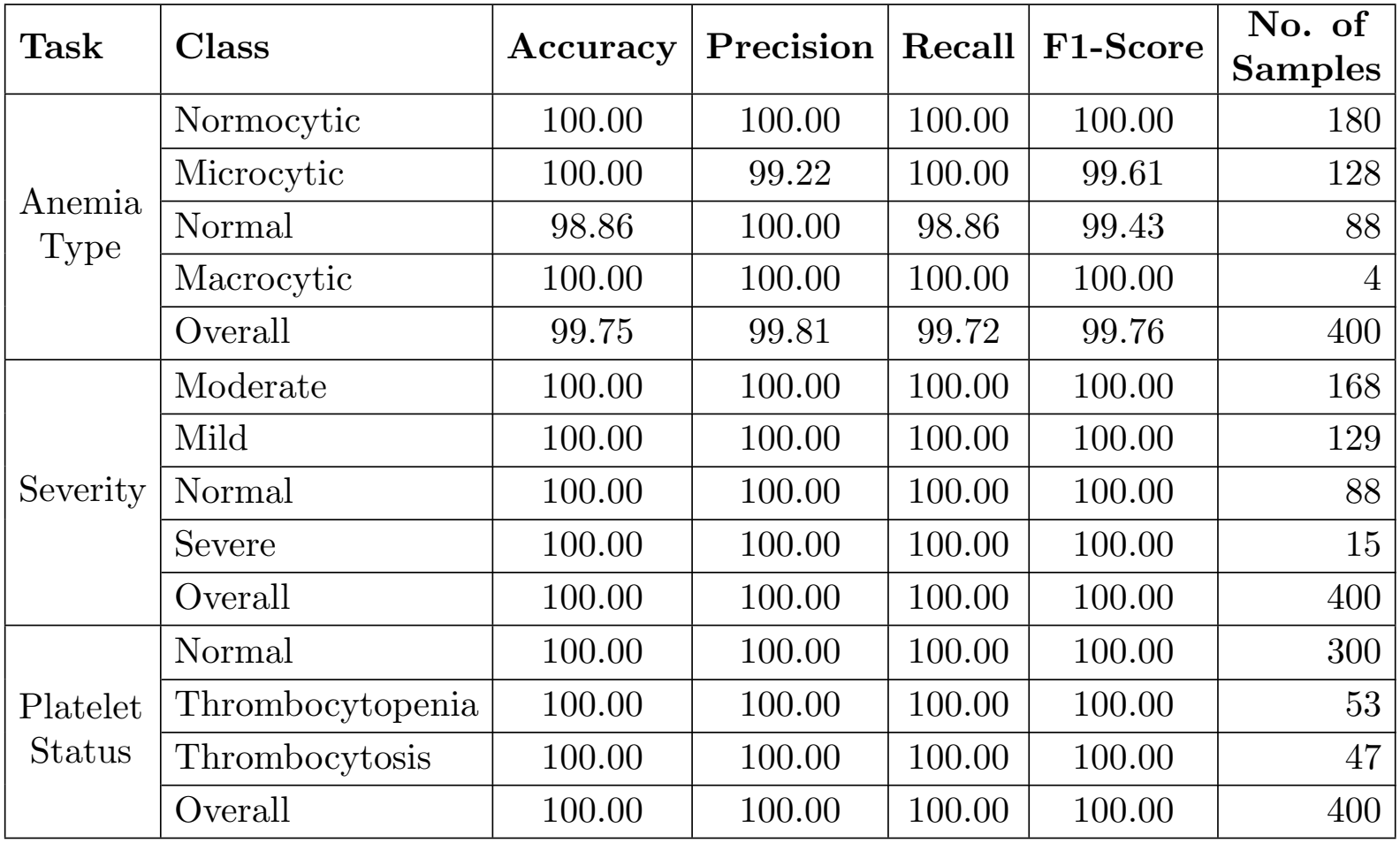
Class-wise performance of the RF model across three hematological diagnostic tasks.

| **Task** | **Class** | **Accuracy** | **Precision** | **Recall** | **F1-Score** | **No. of Samples** |
|---|---|---|---|---|---|---|
| Anemia Type | Normocytic | 100.00 | 100.00 | 100.00 | 100.00 | 180 |
|  | Microcytic | 100.00 | 99.22 | 100.00 | 99.61 | 128 |
|  | Normal | 98.86 | 100.00 | 98.86 | 99.43 | 88 |
|  | Macrocytic | 100.00 | 100.00 | 100.00 | 100.00 | 4 |
|  | Overall | 99.75 | 99.81 | 99.72 | 99.76 | 400 |
| Severity | Moderate | 100.00 | 100.00 | 100.00 | 100.00 | 168 |
|  | Mild | 100.00 | 100.00 | 100.00 | 100.00 | 129 |
|  | Normal | 100.00 | 100.00 | 100.00 | 100.00 | 88 |
|  | Severe | 100.00 | 100.00 | 100.00 | 100.00 | 15 |
|  | Overall | 100.00 | 100.00 | 100.00 | 100.00 | 400 |
| Platelet Status | Normal | 100.00 | 100.00 | 100.00 | 100.00 | 300 |
|  | Thrombocytopenia | 100.00 | 100.00 | 100.00 | 100.00 | 53 |
|  | Thrombocytosis | 100.00 | 100.00 | 100.00 | 100.00 | 47 |
|  | Overall | 100.00 | 100.00 | 100.00 | 100.00 | 400 |

Further insights into the robustness and generalization capability of the RF model are presented in Figure 5. The learning curve demonstrates stable convergence, with both training and test accuracies increasing consistently as the number of training samples grows, ultimately reaching 99.92% and 99.75%, respectively, as illustrated in Figure 5(a). The small gap between the two curves suggests minimal overfitting and strong generalization capability. Similarly, the 10-fold cross-validation results obtained on the entire dataset, as shown in Figure 5(b), demonstrate highly consistent performance across all folds, with a mean validation exact-match accuracy of 99.68% and a low standard deviation of 0.46%, indicating the stability and reliability of the model. Furthermore, the macro-average Receiver Operating Characteristic (ROC) curve shown in Figure 5(c) achieved an AUC of 1.000, indicating excellent class separability and strong discriminative capability across all diagnostic tasks.

**Fig 5.**
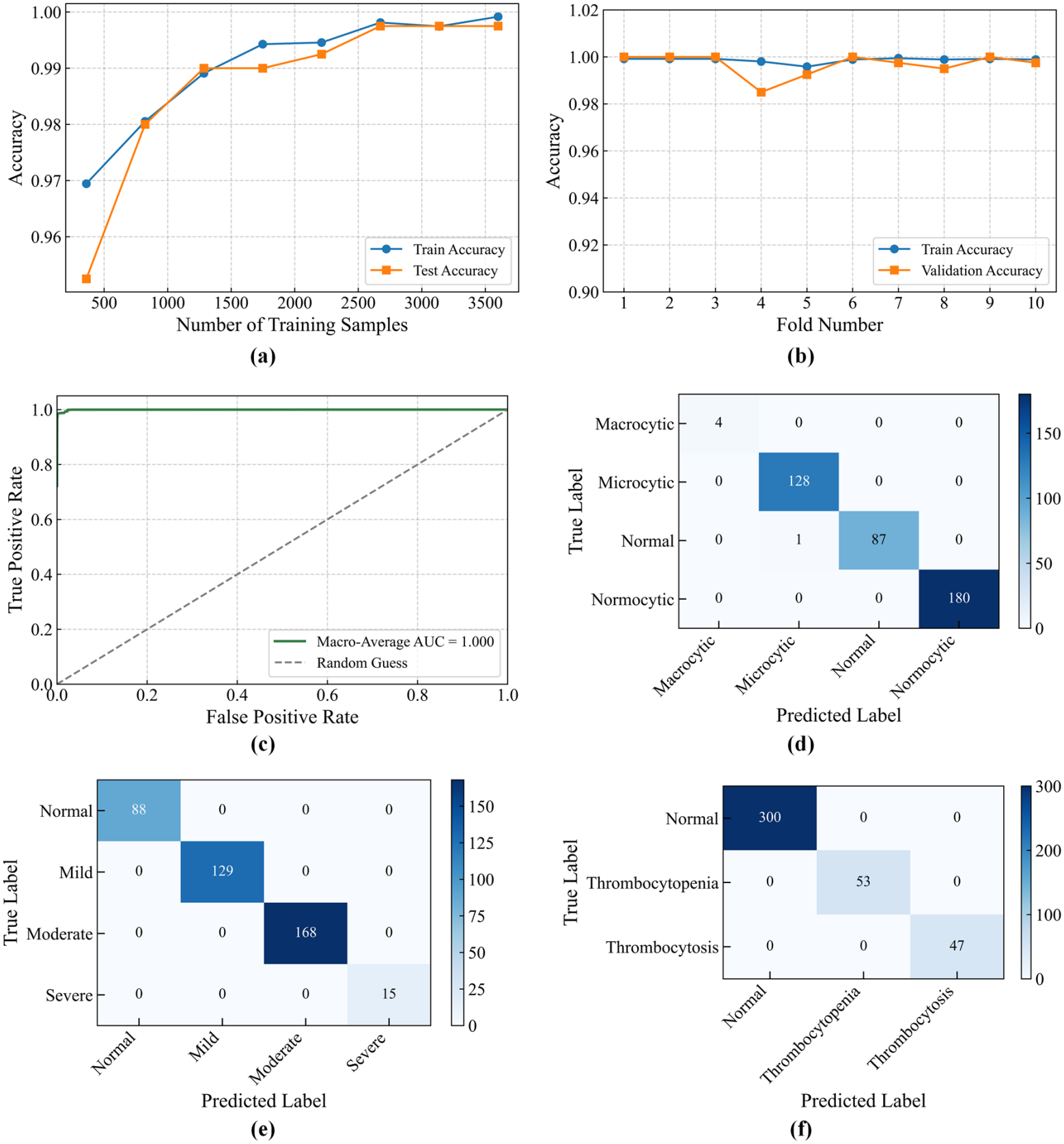
RF results: (a) learning curve; (b) 10-fold cross-validation accuracy; (c) macro-average ROC curve; (d) confusion matrix on anemia task; (e) confusion matrix on severity task; (f) confusion matrix on platelets disorder task.

Moreover, the confusion matrices for anemia type, severity, and platelet disorder classification are presented in Figure 5(d)–(f). For anemia type prediction, only a single Normal case was misclassified as Microcytic anemia, while all Macrocytic, Microcytic, and Normocytic cases were correctly identified, resulting in near-perfect classification performance. In contrast, severity and platelet disorder prediction achieved perfect classification, with all samples correctly assigned to their respective classes. Consequently, the limited confusion between classes highlights the strong discriminative power of the selected CBC features and demonstrates the effectiveness of the proposed multi-task framework in capturing distinct hematological patterns across all diagnostic tasks.

### 3.2 External Validation

To further assess the robustness and external validity of the proposed hematological disorder classification system, an independent external validation was conducted using the dataset employed in the study by [7]. This dataset consists of CBC measurements collected from patients who underwent hematological examinations at Eureka Diagnostic Center, Lucknow, India, between September and December 2020. Although 400 patient records were initially selected, the original study retained 364 eligible subjects after excluding pregnant women, infants, young children, and other ineligible cases according to predefined study criteria. For consistency with the age criteria adopted in the present study, records corresponding to individuals younger than 15 years were further excluded, resulting in a final external validation cohort of 350 subjects. As the dataset did not contain diagnostic labels, a rule-based labeling procedure based on established hematological reference criteria was applied to assign anemia type, severity level, and platelet disorder categories, as summarized in Table 8. The resulting labeled dataset was subsequently used to evaluate the generalization performance of the proposed model on an independent population.

**Table 8.** Diagnosis class distribution of the external validation dataset.

| **Category** | **Diseases** |  |  | **Count** | **Total Count** |
|---|---|---|---|---|---|
| Non-coexisting | Normal |  |  | 125 | 125 |
|  | Anemia | Normocytic | Moderate | 39 | 107 |
|  |  |  | Mild | 66 |  |
|  |  |  | Severe | 2 |  |
|  |  | Microcytic | Moderate | 23 | 36 |
|  |  |  | Mild | 5 |  |
|  |  |  | Severe | 8 |  |
|  |  | Macrocytic | Moderate | 7 | 12 |
|  |  |  | Mild | 4 |  |
|  |  |  | Severe | 1 |  |
|  | Platelets Diseases | Thrombocytopenia |  | 22 | 23 |
|  |  | Thrombocytosis |  | 1 |  |
| Coexisting | Thrombocytopenia | Mild Normocytic Anemia |  | 14 | 37 |
|  |  | Moderate Normocytic Anemia |  | 14 |  |
|  |  | Mild Microcytic Anemia |  | 3 |  |
|  |  | Severe Normocytic Anemia |  | 2 |  |
|  |  | Moderate Microcytic Anemia |  | 1 |  |
|  |  | Moderate Macrocytic Anemia |  | 1 |  |
|  |  | Severe Microcytic Anemia |  | 1 |  |
|  |  | Severe Macrocytic Anemia |  | 1 |  |
|  | Thrombocytosis | Moderate Microcytic Anemia |  | 4 | 10 |
|  |  | Moderate Normocytic Anemia |  | 2 |  |
|  |  | Mild Normocytic Anemia |  | 2 |  |
|  |  | Mild Microcytic Anemia |  | 1 |  |
|  |  | Moderate Macrocytic Anemia |  | 1 |  |

The external validation results are summarized in Table 9. The proposed model achieved an overall accuracy of 98.57%, with a precision of 99.27%, recall of 99.22%, and macro F1-score of 99.22%, demonstrating strong generalization to an independent patient cohort. For anemia classification, the model attained 98.57% accuracy and an F1-score of 97.67%, indicating robust discrimination of anemia subtypes in unseen data. Notably, severity and platelet disorder prediction achieved perfect performance, with all evaluation metrics reaching 100.00%. The narrow confidence intervals further confirm the stability and reliability of the predictions. These results suggest that the proposed RF model successfully captures clinically meaningful hematological patterns that remain consistent across different populations and laboratory settings. Overall, the external validation study confirms the robustness, generalizability, and practical applicability of the proposed hematological diagnostic framework.

**Table 9.** Performance metrics of the proposed model on the external validation cohort.

| **Task** | **Accuracy** | **Precision** | **Recall** | **F1-score** | **95% CI** |
|---|---|---|---|---|---|
| Anemia | 98.57 | 97.82 | 97.67 | 97.67 | 97.14–99.71 |
| Severity | 100.00 | 100.00 | 100.00 | 100.00 | 100.00–100.00 |
| Platelet | 100.00 | 100.00 | 100.00 | 100.00 | 100.00–100.00 |
| Overall | 98.57 | 99.27 | 99.22 | 99.22 | 97.14–99.71 |

## 4 Discussion

### 4.1 Comparison with Previous Studies

A broader comparison with recent hematological disease classification studies is presented in Table 1. Most prior studies focused on anemia detection, subtype classification, or other single hematological abnormalities using ML models, typically addressing only two to four conditions. Moreover, most existing studies considered non-coexisting hematological disorders, whereas [6] investigated only two coexisting diseases and achieved an accuracy of 90.70%. Dataset sizes ranged from 364 to 20,000 samples, while the number of features varied between 5 and 28. Likewise, reported performance ranged from 85.70% to 99.82%, with the highest accuracy achieved by [8] for a four-class anemia classification task using only five features without considering disease co-occurrence. In contrast, the proposed study addresses six hematological condition groups using 4,000 samples and 11 features comprising nine CBC-derived parameters and two demographic variables. Consequently, despite the increased diagnostic complexity associated with modeling both individual and coexisting hematological abnormalities, the proposed RF model achieved an accuracy of 99.75%, demonstrating competitive performance while providing a more comprehensive diagnostic framework.

### 4.2 Feature Ablation Analysis

The effect of each CBC feature on RF performance was examined through feature ablation, as presented in Table 10. The model maintained a mean macro-F1 score of 99.92% when RBC, HCT, MCH, MCHC, RDW, WBC, or age was excluded. In contrast, excluding gender, MCV, or Hb reduced the score to 98.92%, 95.72%, and 95.43%, respectively. Platelet count had a greater effect, as its exclusion lowered the score to 81.55%. When Hb, MCV, and platelet count were all excluded, the score fell to 72.10%. However, the model retained some ability to predict the target labels using the remaining CBC features. This suggests that these features also contain useful information for classification, although they may be related to the features used to create the labels.

**Table 10.** Feature ablation results of the multi-task Random Forest model.

| **Feature Setting** | **Features** | **Anemia** |  | **Severity** |  | **Platelet Disorder** |  | **Overall** |  |
|  |  | **Acc** | **F1** | **Acc** | **F1** | **Acc** | **F1** | **Acc** | **F1** |
|---|---|---|---|---|---|---|---|---|---|
| All | 11 | 99.75 | 99.76 | 100.00 | 100.00 | 100.00 | 100.00 | 99.75 | 99.92 |
| −RBC | 10 | 99.75 | 99.76 | 100.00 | 100.00 | 100.00 | 100.00 | 99.75 | 99.92 |
| −HCT | 10 | 99.75 | 99.76 | 100.00 | 100.00 | 100.00 | 100.00 | 99.75 | 99.92 |
| −MCH | 10 | 99.75 | 99.76 | 100.00 | 100.00 | 100.00 | 100.00 | 99.75 | 99.92 |
| −MCHC | 10 | 99.75 | 99.76 | 100.00 | 100.00 | 100.00 | 100.00 | 99.75 | 99.92 |
| −RDW | 10 | 99.75 | 99.76 | 100.00 | 100.00 | 100.00 | 100.00 | 99.75 | 99.92 |
| −WBC | 10 | 99.75 | 99.76 | 100.00 | 100.00 | 100.00 | 100.00 | 99.75 | 99.92 |
| −Age | 10 | 99.75 | 99.76 | 100.00 | 100.00 | 100.00 | 100.00 | 99.75 | 99.92 |
| −Gender | 10 | 98.75 | 98.91 | 97.75 | 97.85 | 100.00 | 100.00 | 97.50 | 98.92 |
| −MCV | 10 | 96.50 | 87.17 | 100.00 | 100.00 | 100.00 | 100.00 | 96.50 | 95.72 |
| −Hb | 10 | 96.75 | 97.20 | 91.50 | 89.10 | 100.00 | 100.00 | 90.50 | 95.43 |
| −PLATELETS | 10 | 99.75 | 99.76 | 100.00 | 100.00 | 79.00 | 44.89 | 79.00 | 81.55 |
| −Hb, −MCV | 9 | 93.00 | 84.97 | 91.25 | 88.86 | 100.00 | 100.00 | 87.00 | 91.28 |
| −Hb, −PLATELETS | 9 | 95.75 | 96.34 | 91.00 | 88.49 | 79.00 | 46.14 | 73.00 | 76.99 |
| −MCV, −PLATELETS | 9 | 96.50 | 87.17 | 100.00 | 100.00 | 78.75 | 43.88 | 76.75 | 77.02 |
| **−Hb, −MCV, −PLATELETS** | **8** | **92.75** | **84.76** | **90.75** | **88.25** | **78.25** | **43.27** | **70.25** | **72.10** |
| **Hb + MCV + PLATELETS** | **3** | **95.50** | **96.23** | **96.25** | **96.46** | **100.00** | **100.00** | **95.50** | **97.56** |

In comparison, a model using only Hb, MCV, and platelet count achieved a mean macro-F1 score of 97.56%. These findings show that the three features play a major role in the model’s performance, while the remaining features provide some additional predictive information. Since the target labels were created using predefined CBC-based rules, further testing with independently confirmed clinical labels is needed to determine whether the model can identify clinical conditions beyond reproducing those rules.

### 4.3 Explainability

To improve the interpretability of the selected RF model, SHAP analysis was performed for all three diagnostic tasks, as illustrated in Figure 6(a)–(c). The SHAP summary plots show that the model relies primarily on clinically relevant CBC parameters for each task. For anemia classification, MCV and Hb emerged as the most influential features, aligning with established anemia diagnostic criteria. For severity prediction, Hb showed the highest contribution, followed by several erythrocyte-related indices, confirming its central role in determining anemia severity. In contrast, platelet disorder classification was dominated almost entirely by platelet count, with minimal contributions from other features.

**Fig 6.**
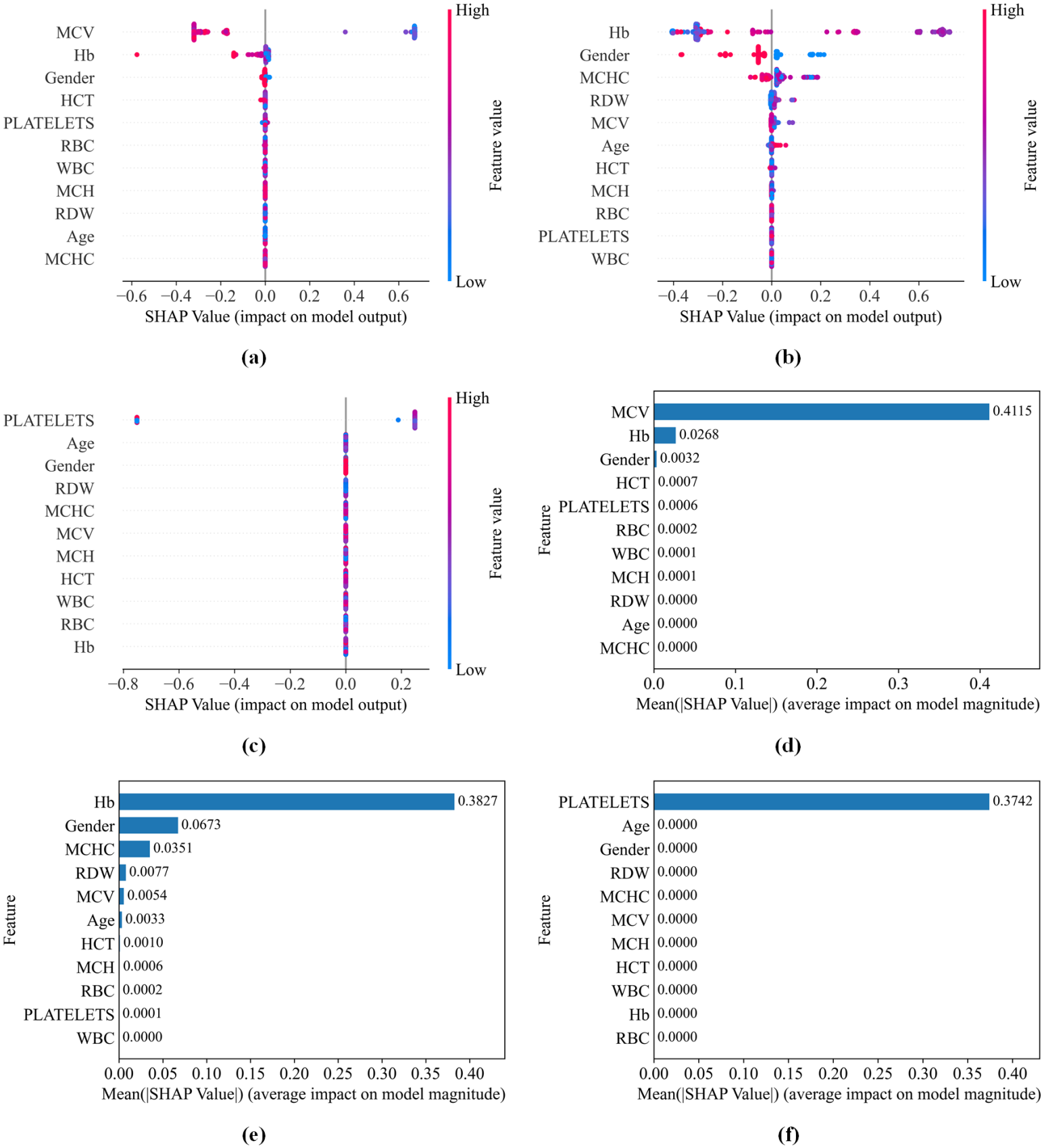
SHAP summary plots for (a) the anemia task; (b) the severity task; and (c) the platelet disorder task, along with SHAP feature importance plots for (d) the anemia task; (e) the severity task; and (f) the platelet disorder task.

In addition, the SHAP feature importance analysis presented in Figure 6(d)–(f) further quantifies the relative contribution of each CBC parameter across the three diagnostic tasks. For the anemia classification task, MCV emerged as the most influential feature with a mean absolute SHAP value of 0.4115, followed by Hb at 0.0268, indicating that the model primarily relies on red blood cell size characteristics for anemia subtype differentiation. For severity classification, Hb was the dominant predictor with a SHAP value of 0.3827, substantially higher than all other features, confirming its central role in determining anemia severity based on clinical criteria. In contrast, platelet disorder classification was driven almost exclusively by platelet count with a SHAP value of 0.3742, while all remaining parameters contributed negligibly.

To further enhance patient-level interpretability, SHAP waterfall plots were analyzed for representative predictions across the three diagnostic tasks, as illustrated in Figure 7(a)–(c). The waterfall plot is a local interpretability tool that starts from a baseline value and visualizes how individual features positively or negatively contribute to the final prediction, enabling identification of the most influential factors and their directional effects. For anemia morphology prediction, the model output increased from a baseline of 0.319 to 1.000, mainly driven by low MCV (72.4 fL, +0.67) and supported by Hb (11.1 g/dL, +0.01), highlighting erythrocyte size as the key determinant. Likewise, in severity prediction, the output rose from 0.320 to 1.000, with Hb contributing the largest effect (+0.59), followed by MCHC (+0.04), Gender (+0.02), and RDW (+0.01), confirming Hb as the primary severity indicator. In contrast, platelet disorder prediction increased from a baseline of 0.751 to 1.000 almost entirely due to platelet count (407,000/*µ*L, +0.25), while all other features contributed negligibly.

**Fig 7.**
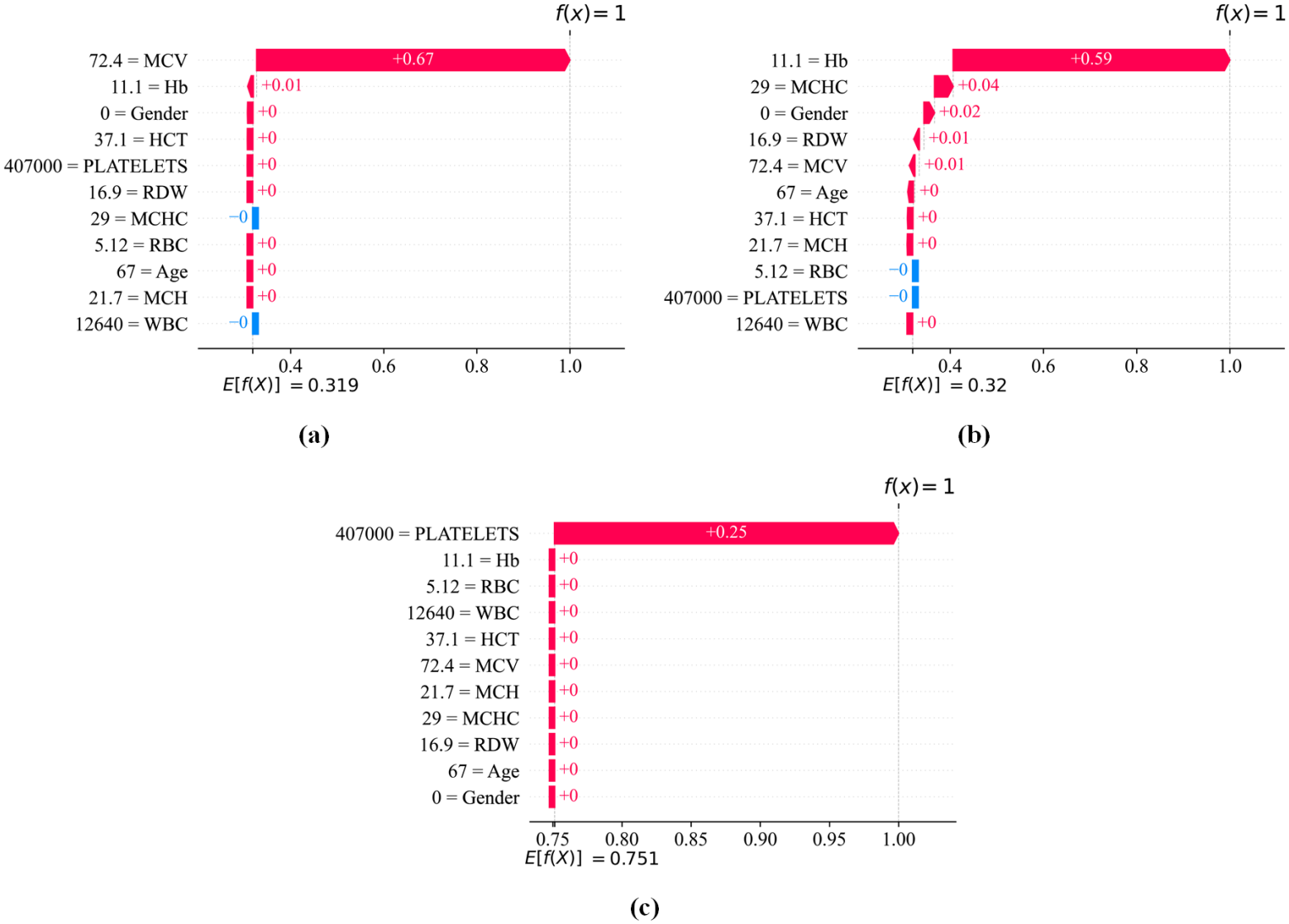
SHAP waterfall plots for (a) the anemia task; (b) the severity task; and (c) the platelet disorder task.

Overall, the SHAP-based global and local analyses consistently demonstrate that the RF model relies on clinically meaningful and task-specific hematological biomarkers, reinforcing the transparency, robustness, and clinical validity of the proposed multi-task diagnostic framework for coexisting anemia and platelet disorder classification.

### 4.4 Android Application

To translate the diagnostic model into a practical clinical tool, an Android mobile application named *CBC Diagnosis* was developed to enable real-time, offline prediction of hematological disorders using routine CBC data. The trained RF model was converted into ONNX format, allowing for efficient on-device inference without the need for internet connectivity. The application features a user-friendly interface, as illustrated in Figure 8, where users can input patient age, gender, and nine standard hematological parameters: RBC, Hb, HCT, MCV, MCH, MCHC, and RDW, WBC, and platelets. After clicking the Diagnose button, the app displays the predicted condition.

**Fig 8.**
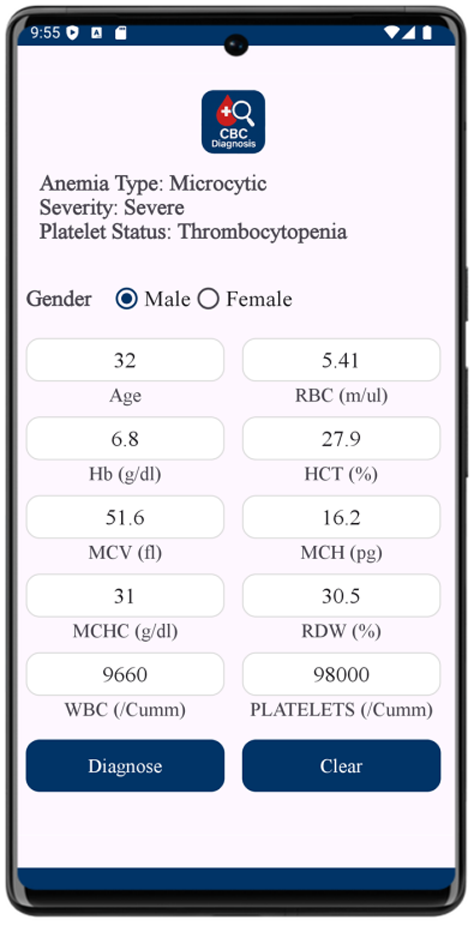
Android application showing the detection results of coexisting anemia and platelet disorders using simulated data for demonstration purposes.

To evaluate performance across devices, the application was tested on a range of Android smartphones, including the Samsung Galaxy S10 Plus, Redmi Note 9S, and Samsung Galaxy S21. As shown in Table 11, inference latency ranged from 141 to 280 milliseconds, demonstrating consistent responsiveness. The application is lightweight and broadly accessible, requiring only a 1.6 GHz quad-core processor, 1 GB of RAM (2 GB recommended), and Android 8.0 or higher. These results support the feasibility of deploying machine learning–based diagnostic tools on mobile platforms, facilitating rapid hematological screening in both clinical environments and resource-limited settings.

**Table 11.**
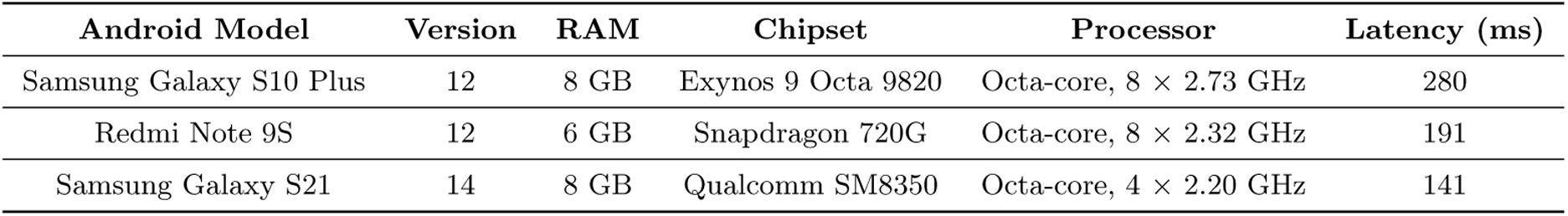
Mobile Performance Benchmarking for CBC-Based Hematological Diagnosis.

| **Android Model** | **Version** | **RAM** | **Chipset** | **Processor** | **Latency (ms)** |
|---|---|---|---|---|---|
| Samsung Galaxy S10 Plus | 12 | 8 GB | Exynos 9 Octa 9820 | Octa-core, 8 × 2.73 GHz | 280 |
| Redmi Note 9S | 12 | 6 GB | Snapdragon 720G | Octa-core, 8 × 2.32 GHz | 191 |
| Samsung Galaxy S21 | 14 | 8 GB | Qualcomm SM8350 | Octa-core, 4 × 2.20 GHz | 141 |

## 5 Conclusion

This study presents a machine learning-based, three-task classification framework that predicts anemia type, anemia severity, and platelet disorder from nine CBC-related and demographic features, covering six broad hematological condition groups and their coexisting combinations. The model was trained on the custom CBCBD4000 Hematology Dataset, which comprises 4,000 threshold-based annotated CBC records generated using clinically established reference ranges and reviewed for clinical consistency by a practicing hematologist and an MBBS physician from diagnostic centers in Noakhali-3814, Bangladesh. Among the four evaluated classifiers, the RF algorithm was selected due to its superior performance in distinguishing between classes, including minority conditions. To enhance interpretability, SHAP-based XAI analysis was integrated to quantify feature contributions and provide both global and patient-level explanations of model decisions, improving clinical transparency and trustworthiness. The final model was deployed offline in a custom-developed Android application, providing fast, low-cost, and interpretable diagnostic support for end users. Overall, this work highlights the practical potential of AI-based hematological analysis using minimal and widely available test data to facilitate early and accessible clinical decision-making, and the present study focuses on adults aged 15–100 years. To further enhance the clinical utility of the proposed system, future work will focus on expanding the dataset to include additional hematological diseases, integrating complementary diagnostic tests alongside CBC parameters to improve diagnostic confirmation, and developing multimodal frameworks that combine CBC data with peripheral blood smear images for more comprehensive hematological assessment.

## Data Availability

The dataset used in this study (BDCBC4000) is publicly available at GitHub: https://github.com/shahadathhossen/CBCBD4000. The repository provides access to the dataset and supporting resources used in this study.

## Acknowledgements and Declarations

## Data Availability Statement

The complete blood count (CBC) dataset used in this study was constructed as part of this work and has been made publicly available in a GitHub repository: https://github.com/shahadathhossen/CBCBD4000. This release aims to support reproducible research and further development in the field.

## Ethical Approval

Ethical approval was obtained from the Ethics Committee of Noakhali Science and Technology University under Reference No. NSTU/SCI/EC/2026/680.

## Acknowledgments

During the preparation of this manuscript, the authors used ChatGPT (OpenAI, GPT-5.2) for language editing, grammar checking, and improving clarity. The authors carefully reviewed and edited the generated output and accept full responsibility for the content of this publication.

## References

1. S.-R. Pasricha and G. Moir-Meyer, ”Measuring the global burden of anaemia,” The Lancet Haematology, vol. 10, no. 9, pp. e696–e697, Sep. 2023. [Online]. Available: 10.1016/S2352-3026(23)00171-0

2. M. J. Marin, X. M. R. van Wijk, P. D. Boothe, N. S. Harris, and W. E. Winter, ”An Introduction to the Complete Blood Count for Clinical Chemists: Red Blood Cells,” J. Appl. Lab. Med., vol. 9, no. 5, pp. 1025–1039, Sep. 2024. [Online]. Available: 10.1093/jalm/jfae031

3. D. Sun et al., ”A novel method for screening malignant hematological diseases by constructing an optimal machine learning model based on blood cell parameters,” BMC Med. Inform. Decis. Mak., vol. 25, no. 1, Dec. 2025. [Online]. Available: 10.1186/s12911-025-02892-1

4. Y. Cheng, C. Chen, J. Yang, H. Yang, M. Fu, X. Zhong, B. Wang, M. He, Z. Hu, Z. Zhang, et al., ”Using machine learning algorithms to predict hospital acquired thrombocytopenia after operation in the intensive care unit: a retrospective cohort study,” Diagnostics, vol. 11, p. 1614, 2021. [Online]. Available: 10.3390/diagnostics11091614

5. S. Pullakhandam and S. McRoy, ”Classification and explanation of iron deficiency anemia from complete blood count data using machine learning,” BioMedInformatics, vol. 4, no. 1, 2024. [Online]. Available: 10.3390/biomedinformatics4010036

6. W. Tepakhan, W. Srisintorn, T. Penglong, and P. Saelue, ”Machine learning approach for differentiating iron deficiency anemia and thalassemia using random forest and gradient boosting algorithms,” Sci. Rep., vol. 15, no. 1, Dec. 2025. [Online]. Available: 10.1038/s41598-025-01458-5

7. R. Vohra, A. Hussain, A. K. Dudyala, J. Pahareeya, and W. Khan, ”Multiclass classification algorithms for the diagnosis of anemia in an outpatient clinical setting,” PLoS ONE, vol. 17, no. 7, Jul. 2022. [Online]. Available: 10.1371/journal.pone.0269685

8. T. Karagül Yıldız, N. Yurtay, and B. Öneç, ”Classifying anemia types using artificial learning methods,” Eng. Sci. Technol. Int. J., vol. 24, no. 1, 2021. [Online]. Available: 10.1016/j.jestch.2020.12.003

9. W. Song et al., “Age and sex specific reference intervals of 13 hematological analytes in Chinese children and adolescents aged from 28 days up to 20 years: The PRINCE study,” Clin. Chem. Lab. Med., vol. 60, no. 8, pp. 1250–1260, Aug. 2022, doi: 10.1515/cclm-2022-0304.

10. B. J. Bain, I. Bates, and M. A. Laffan, “Reference ranges and normal values,” in Dacie and Lewis Practical Haematology, 12th ed. London, U.K.: Elsevier, 2020, ch. 2, p. 11.

11. E. M. Keohane, C. N. Otto, and J. M. Walenga, Rodak’s Hematology: Clinical Principles and Applications, 4th ed. Philadelphia, PA, USA: Saunders (Elsevier), 2019.

12. E. M. Keohane, C. N. Otto, and J. M. Walenga, “Anemia,” in Rodak’s Hematology: Clinical Principles and Applications, 4th ed. Philadelphia, PA, USA: Saunders (Elsevier), 2019, ch. 18, p. 249.

13. F. Firkin, C. Chesterman, D. Penington, and B. Rush, “Haemorrhagic Disorders,” in de Gruchy’s Clinical Haematology in Medical Practice, 5th ed. Chichester, U.K.: Wiley-Blackwell, 1991, ch. 15, p. 350.

14. F. Firkin, C. Chesterman, D. Penington, and B. Rush, “Haemorrhagic Disorders,” in de Gruchy’s Clinical Haematology in Medical Practice, 5th ed. Chichester, U.K.: Wiley-Blackwell, 1991, ch. 15, p. 373.

15. World Health Organization, Haemoglobin concentrations for the diagnosis of anaemia and assessment of severity. Geneva, Switzerland: WHO, 2011. [Online]. Available: https://www.who.int/publications/i/item/WHO-NMH-NHD-MNM11.1

16. W. Xing and Y. Bei, ”Medical Health Big Data Classification Based on KNN Classification Algorithm,” IEEE Access, vol. 8, pp. 28808–28819, 2020, doi: 10.1109/ACCESS.2019.2955754.

17. N. R. Panda, ”A Review on Logistic Regression in Medical Research,” National Journal of Community Medicine, vol. 13, no. 4, pp. 265–270, Apr. 2022.

18. S. Hossen, M. O. Ali, M. A. Rashid, and H. Higa, ”Development of proning pose classification system for selfcare of COVID-19 patients,” Progress in Engineering Science, vol. 2, no. 2, 2025, Art. no. 100064, ISSN 2950-4252. [Online]. Available: 10.1016/j.pes.2025.100064

19. N. J. Apao, L. S. Feliscuzo, C. L. S. Romana, and J. Tagaro, ”Multiclass classification using random forest algorithm to prognosticate the level of activity of patients with stroke,” International Journal of Science and Technology Research, vol. 9, pp. 1233–1240, 2020. [Online]. Available: https://api.semanticscholar.org/CorpusID:216654256

